# A genomic lakehouse for querying and updating a clinical-scale exome cohort locally: benchmarking Parquet and DuckDB against joint VCF/BCF files and bcftools on 3,202 exomes

**DOI:** 10.64898/2026.12.06.26369794

**Authors:** Pedro G. Mesquita, Anderson C. dos Santos, Amanda M. R. Lamas, Daniel C. Cardoso, Rafael H. Jácomo, Lídia F. A. Nery, Gustavo B. Barra

## Abstract

Clinical laboratories accumulate exomes but rarely query them as a cohort, although their own population is the natural reference for variant frequency and sample quality control. The usual cohort format, a joint VCF file queried with bcftools, must be rewritten whenever samples are added. We compared it with per-sample Parquet files queried in SQL with DuckDB on a mini PC, using the exome regions of the 3,202 samples of the 1000 Genomes Project (all 48 INFO and FORMAT fields), six cohort sizes, and eleven routine queries. With bcftools on the joint files as the comparative method, concordance of answers exceeded 99.99% in every comparison across 2,032,638 distinct alleles. At 3,202 samples, Parquet occupied 1.22 times the disk space of the joint VCF.gz, and the indexed joint files were faster for gene and panel lookups (0.3 and 0.8 s; DuckDB 2.8 s). For cohort-wide questions, like allele frequencies, variants per sample, population joins, and sample quality control, DuckDB took 0.6 to 12 s and bcftools on VCF.gz 2 to 56 min (126 to 2,068 times longer). Doubling the cohort doubled DuckDB time but nearly tripled bcftools time. Building a 1,000-sample cohort in batches of 25 took 4 min with Parquet, against 86 and 236 min merging batches into or rebuilding the joint VCF.gz, and at 3,202 samples adding 25 exomes took 7 s with Parquet against 25 min with the joint file. A laboratory can keep its exome cohort queryable, and updated after every run, on one desktop computer.

**Highlights:**

- A 3,202-exome cohort was queried on one mini PC with 32 GB of memory
- Parquet and joint VCF answers agreed within 0.01% in every comparison
- Cohort-wide queries took seconds with DuckDB and up to 56 min with bcftools
- Adding 25 exomes took 7 s with Parquet versus 25 min with a joint VCF.gz
- Indexed joint VCF files remained faster for single-gene and panel lookups

## 1. Introduction

Exome sequencing is recommended as a first- or second-tier test for children with congenital anomalies or intellectual disability [1], and single laboratories have reported series of 500 to 3,040 clinical exomes [2–4]. These exomes are usually kept as one file per patient and interpreted one at a time. For population frequency, a criterion of the ACMG/AMP guidelines [5], laboratories turn to public references such as gnomAD [6], which provide aggregate frequencies computed with fixed filters in populations that underrepresent many groups, including the Brazilian one.

Several routine questions are better answered with the laboratory’s own cohort: how often a variant occurs among the patients the laboratory serves, whether the quality metrics of a new sample, such as the number of variants or the spread of allele fractions used to detect contamination [7], fall within the range of previous samples, and whether the genetic sex matches the registered one. As with reference intervals in clinical chemistry [8], such comparisons are most informative when derived from the laboratory’s own population, methods, and instruments, and they must be recomputed as samples accumulate.

The usual way to hold a cohort is one joint file in the Variant Call Format (VCF) or its binary form, BCF, with one row per variant and one column per sample, queried with bcftools [9,10]. A positional index lets bcftools jump to a genomic region [11], but questions that cross the whole cohort, such as counting variants per sample, require reading every record, VCF has no joins or statistical functions, and adding samples means rewriting the file. Systems built for variant data at scale, such as ADAM, SeQuiLa, and Hail on Apache Spark clusters [12–14], distributed warehouses [15], sparse arrays in TileDB [16], specialized compressors [17,18], and relational models [19], mostly assume a cluster or a server set up for genomic data. Clinical laboratories have servers, but they are run by information technology teams for the laboratory information system and other services, and genomic resources usually have to fit into this infrastructure, which was not built for bioinformatics [20]; building and maintaining a dedicated platform competes with that work, so the genomics section depends on other departments to curate and update its own cohort. A simpler design stores each sample as an Apache Parquet file, a columnar format that reads only the columns a query needs [21–23], and queries the files with DuckDB, an embedded analytical database that runs SQL on one computer without a server [24]; this “lakehouse” arrangement keeps the data in open files while offering database-style queries [25]. Parquet has been used for variant files on Hadoop [26] and DuckDB for single-cell data on a laptop [27], but to our knowledge this design has not been compared with joint VCF and BCF files holding the same content, with the answers of both sides checked against each other.

The aim of this study was to compare per-sample Parquet files queried with DuckDB and joint VCF.gz and BCF files queried with bcftools, on one mini PC, in concordance of answers, query time at increasing cohort sizes, disk size, and the cost of adding new samples, using queries drawn from the routine of a clinical laboratory.

## 2. Materials and Methods

### 2.1. Study Design and Data

This was a descriptive benchmark on public data (Figure 1A): the 3,202 samples of the expanded 1000 Genomes Project [28], reanalyzed with DRAGEN v4.4 and distributed through the AWS Open Data registry (bucket 1000genomes-dragen-v4-4-7). The cohort covers five superpopulations (AFR 893, AMR 490, EAS 585, EUR 633, SAS 601) and 26 populations; 1,599 samples are registered as male and 1,603 as female; sex here is the sex registered by the project, and the number of X chromosomes was inferred from the genotypes (Q9). Each hard-filtered per-sample VCF was restricted to the regions of the IDT xGen Exome Hyb Panel v2 [29], padded by 50 bp, to resemble a clinical exome. The joint file of the 3,202 samples has 1,963,481 sites. The data are anonymized and public; no ethics approval was required.

**Figure 1.**
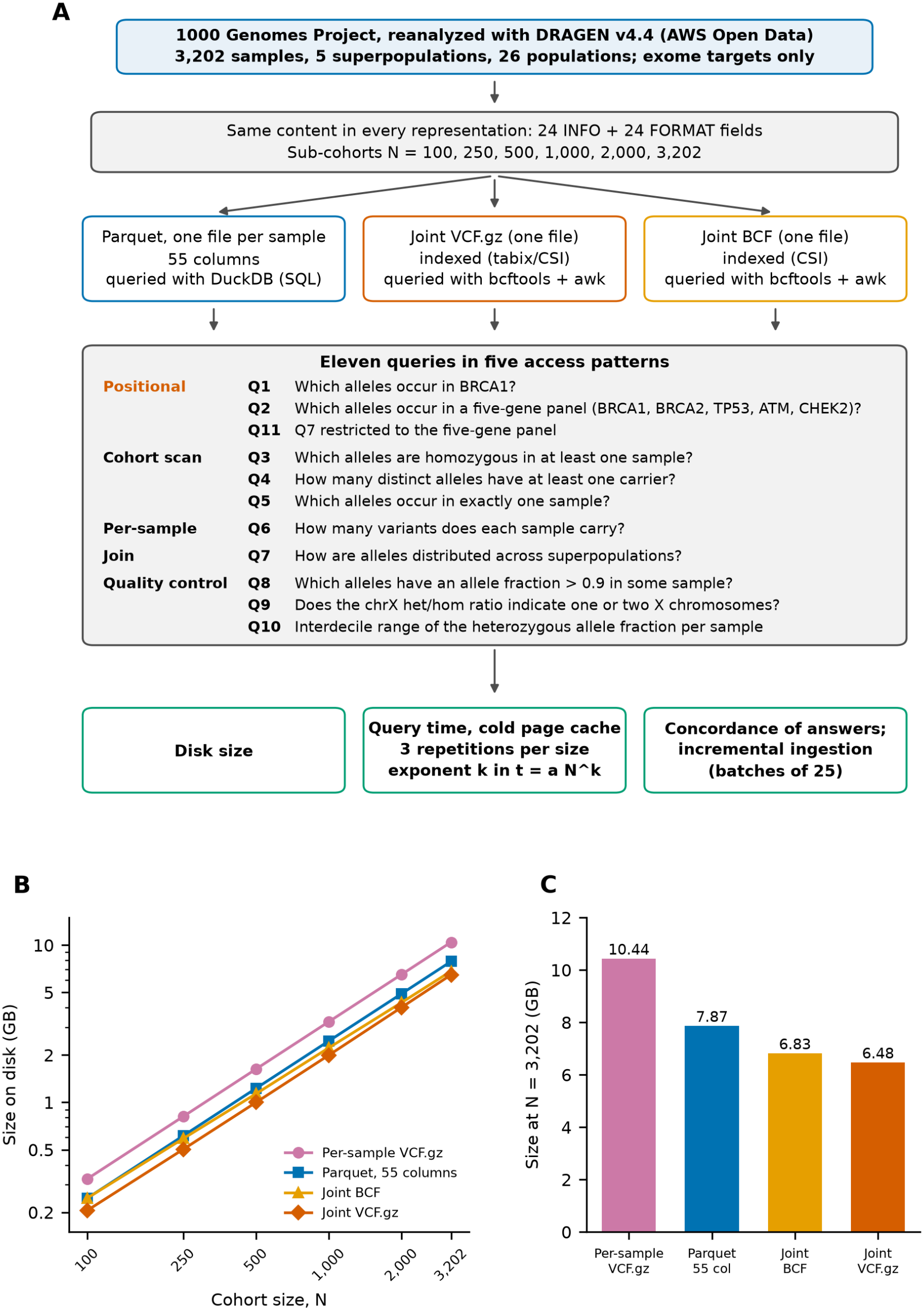
Study design and disk size. (A) Cohort, the three representations with the same content, the eleven queries grouped by access pattern with the clinical question each answers, and the outcomes. (B) Size of each representation by cohort size (both axes logarithmic). (C) Size at the largest cohort. All representations keep the 24 INFO and 24 FORMAT fields.

### 2.2. Representations

The source VCFs declare 24 INFO and 24 FORMAT fields, and every representation kept all of them. The per-sample VCF.gz files were converted with PyArrow to one Parquet file per sample with 55 columns (the seven fixed VCF columns plus the 48 fields); a validation suite checked the fields, the number of variants per sample, 200 random variants per sample, and the absence of duplicate or empty files. The joint VCF.gz was built with bcftools merge and indexed, and the joint BCF was encoded from it with a CSI index.

Nested sub-cohorts of 100, 250, 500, 1,000, 2,000, and 3,202 samples were drawn by random sampling stratified by superpopulation (fixed seed, proportional allocation by the largest-remainder method), so that each kept the proportions of the full cohort (for example, AFR 28, AMR 15, EAS 18, EUR 20, and SAS 19 at 100 samples). The same order defined the ingestion batches.

### 2.3. Queries

Eleven queries reflected three routine uses of a laboratory cohort (Figure 1A): looking up the alleles of a gene or panel during case interpretation, with their frequency in the cohort (Q1, Q2, and Q11); building a local catalog of allele counts, such as homozygous, private, and population-specific alleles (Q3, Q4, Q5, and Q7); and checking the quality of each sample against the others (Q6, Q8, Q9, and Q10). They covered five access patterns, including two in which the joint files were expected to win. Each was written once in SQL for DuckDB and once as a bcftools command, with awk or Python where VCF has no equivalent operation (queries.md in the repository).

Three conventions made the answers comparable. First, the unit of counting was the allele, as in ClinVar and gnomAD [6,30], in its minimal representation. On the joint side, multiallelic rows were split and trimmed against the reference genome with bcftools norm -m -any -f, and alleles were counted as distinct (chromosome, position, reference, alternative) combinations, because the merge can write one allele in two records. For Q5, the carriers of each allele were gathered across these records before the singletons were counted. On the Parquet side, the SQL removed the bases shared by the end and then by the start of the reference and alternative alleles, adjusting the position. Normalizing the per-sample files instead changed nothing, because the differences arose in the merge. Second, a genotype carried an alternative allele whenever any of its alleles was non-reference, which includes hemizygous calls on chrX of male samples, 747 per sample on average, that a list of diploid genotypes would miss. Third, Q9 and Q10 returned values that depend on the computation: the number of samples with a chrX heterozygous/homozygous ratio below 0.2, and the sum of the per-sample interdecile ranges rounded to 0.001, using reference/alternative heterozygous calls with depth of at least 10; this allele-fraction spread is used to detect contamination [7].

### 2.4. Measurement

All measurements ran on one mini PC (GMKtec NucBox K12: AMD Ryzen 7 H 255 with 8 cores and 16 threads, 32 GB of memory, internal NVMe disk) under Windows 11 Pro. The software ran in Ubuntu 24.04 on the Windows Subsystem for Linux (WSL2, kernel 6.18), with 16 threads and 24 GB of memory assigned: Python 3.12.16, PyArrow 24.0.0, DuckDB 1.5.3 (memory limit 4 GB), and bcftools/htslib 1.22/1.22.1. All data files were stored on the Linux file system of WSL2, on the internal NVMe disk. During the measurements, file synchronization services and other user applications were closed, and the computer was kept from sleeping.

Before the measurements, the fastest thread setting of each tool was found with a cold page cache, choosing the smaller setting when two were within 5%: 16 threads for DuckDB (7.7 s against 60.1 s with one thread for Q4, Q5, and Q7 at 1,000 samples), 2 threads for bcftools, which gained little because allele normalization runs on one core (4 to 16 threads within 4% of 2), 2 threads for the merge used in ingestion, and 16 processes for Parquet conversion (thread_sweep.csv in the repository).

Newly written files are slow on their first read, so all joint and Parquet files were read once and evicted before the campaign, which started only when a cold read was below half a warm read (1,000-sample Parquet files: 1,320 MB/s cold, 10,791 MB/s warm). The processor load outside WSL2 was logged every 15 s; a measurement during which it averaged more than one core was repeated, and the campaign started only after 10 min below one core.

Each query ran three times at each cohort size on each representation, in rounds (the first repetition at all sizes before the second). Before every repetition, leftover bcftools processes were terminated, DuckDB spill files were deleted, and the page cache was cleared for the files and indexes the query would read (posix_fadvise(POSIX_FADV_DONTNEED)). A repetition was valid if it ended with exit code zero and a numeric answer within 6 h; processor time and peak memory were recorded. As a control, the 3,202-sample cohort was also queried with a warm page cache, after one unmeasured run had loaded the files into memory: three repetitions with DuckDB and one with bcftools. To separate the cost of allele normalization, the eight queries that normalized inside the bcftools command (all except Q6, Q9, and Q10) were also timed at 1,000 and 3,202 samples on joint files normalized once beforehand with the same command, with three cold repetitions in rounds.

We report medians of the three repetitions, with dispersion as the coefficient of variation for DuckDB and the relative range, (maximum − minimum)/median, for bcftools. For each query and representation, time = a·N^k was fitted by linear regression of log time on log N over the six sizes; k = 1 means time proportional to cohort size, and k above 1 means that doubling the cohort more than doubles the time. Disk size counted the data files without their index files, which at 3,202 samples added 0.77 GB to the per-sample VCF.gz files and less than 1 MB to each joint file. Concordance was assessed as in a method comparison, with bcftools on the joint files as the comparative method and DuckDB on Parquet as the candidate method: for each query and cohort size, it was 100% minus the absolute difference between the two answers, as a percentage of the comparative-method answer, and every non-identical answer was traced allele by allele to its cause. At 1,000 and 3,202 samples, the full answers were also compared item by item: the set of alleles of each allele query (with the superpopulation in Q7 and Q11) and the value of each sample in Q6, Q9, and Q10.

### 2.5. Incremental Ingestion

To measure the cost of adding samples, the cohort was built from zero to 1,000 samples in batches of 25, in the stratified order, and each batch was timed with four strategies: on the Parquet side, conversion from VCF.gz (main comparison) or copying ready Parquet files; on the joint side, merging the batch into the existing joint VCF.gz (“merge batch”, main comparison) or rebuilding the joint file from all per-sample files (“rebuild”). Re-encoding the joint file as BCF was timed as an extra step, with two bcftools threads and 16 conversion processes. The same batch of 25 was also timed three times when it brought the cohort to 2,000 and to 3,202 samples. At these sizes a single merge of all per-sample files hung (4 h with almost no CPU use), so rebuilding was done in two levels, merging blocks of 50 files and then the blocks.

### 2.6. Local Quality-Control Limits

To show the cohort serving as a local reference for sample quality control, four metrics were computed for each of the 3,202 samples in one DuckDB query over the Parquet files, with the genotype rules of the benchmark queries: variants per sample (Q6), the autosomal ratio of heterozygous to homozygous alternative calls, the transition/transversion ratio of single-nucleotide variants, and the interdecile range of the heterozygous allele fraction (Q10). Following CLSI EP28 [8], the lower and upper limits were the nonparametric 2.5th and 97.5th percentiles (rank p(n + 1)), with 90% confidence intervals from 2,000 bootstrap resamples, for the pooled cohort and for each superpopulation (490 to 893 samples, above the minimum of 120 per partition). This analysis is not part of the comparison of representations.

### 2.7. Clinical Questions on the Cohort

To illustrate clinical use, the cohort was joined to ClinVar [30] (GRCh38 file of 29 November 2026; 4,620,133 alleles in the same minimal representation). For each ClinVar allele carried by the cohort, we computed the allele frequency in each superpopulation and its filtering allele frequency (FAF95, the lower bound of the one-sided 95% confidence interval) [31], and compared them with the global frequency recorded in ClinVar itself, from ExAC [32]; even if ExAC included all 2,504 samples of the 1000 Genomes phase 3 release, they would make up at most 4% of its 60,706 individuals. Frequencies of 1% and 5% were taken as generic thresholds for the BS1 and BA1 criteria of the ACMG/AMP guidelines [5]. The analysis used autosomes and pathogenic or likely pathogenic alleles with at least two review stars; counting rules, exclusions, and checks are in the Supplementary Methods. Like Section 2.6, it is not part of the comparison of representations.

## 3. Results

### 3.1. Completeness

All 66 DuckDB cells (11 queries × 6 sizes) and all 132 bcftools cells of the three rounds (11 queries × 6 sizes × 2 joint formats), three repetitions each, were valid. The processor load outside WSL2 averaged 0.44 cores. Sixteen cells of the main comparison (10 of DuckDB and 6 of bcftools) and 4 warm-cache DuckDB cells were measured while it exceeded one core and were repeated; the repetitions replace them. In the 10 DuckDB cells, at 2,000 and 3,202 samples, the load outside WSL2 came again from the Windows kernel and memory compression, which the 16-thread queries themselves set off, so these values include it.

### 3.2. Query Time

The joint files were faster in two of the three positional queries from 250 samples on (Figure 2A). At 3,202 samples, Q1 took 2.77 s with DuckDB, 0.28 s with VCF.gz, and 0.26 s with BCF; Q2 took 2.84, 0.75, and 0.60 s. The ratio of VCF.gz to DuckDB time in Q1 fell from 1.90 at 100 samples to 0.10 at 3,202: DuckDB read the footer of every sample file, so its time grew with N (k = 0.99), whereas the indexed joint file barely grew (k = 0.18 for VCF.gz). Q11, which restricts the population join to the five-gene panel, took 2.91, 3.21, and 1.64 s; BCF overtook DuckDB from 2,000 samples on.

**Figure 2.**
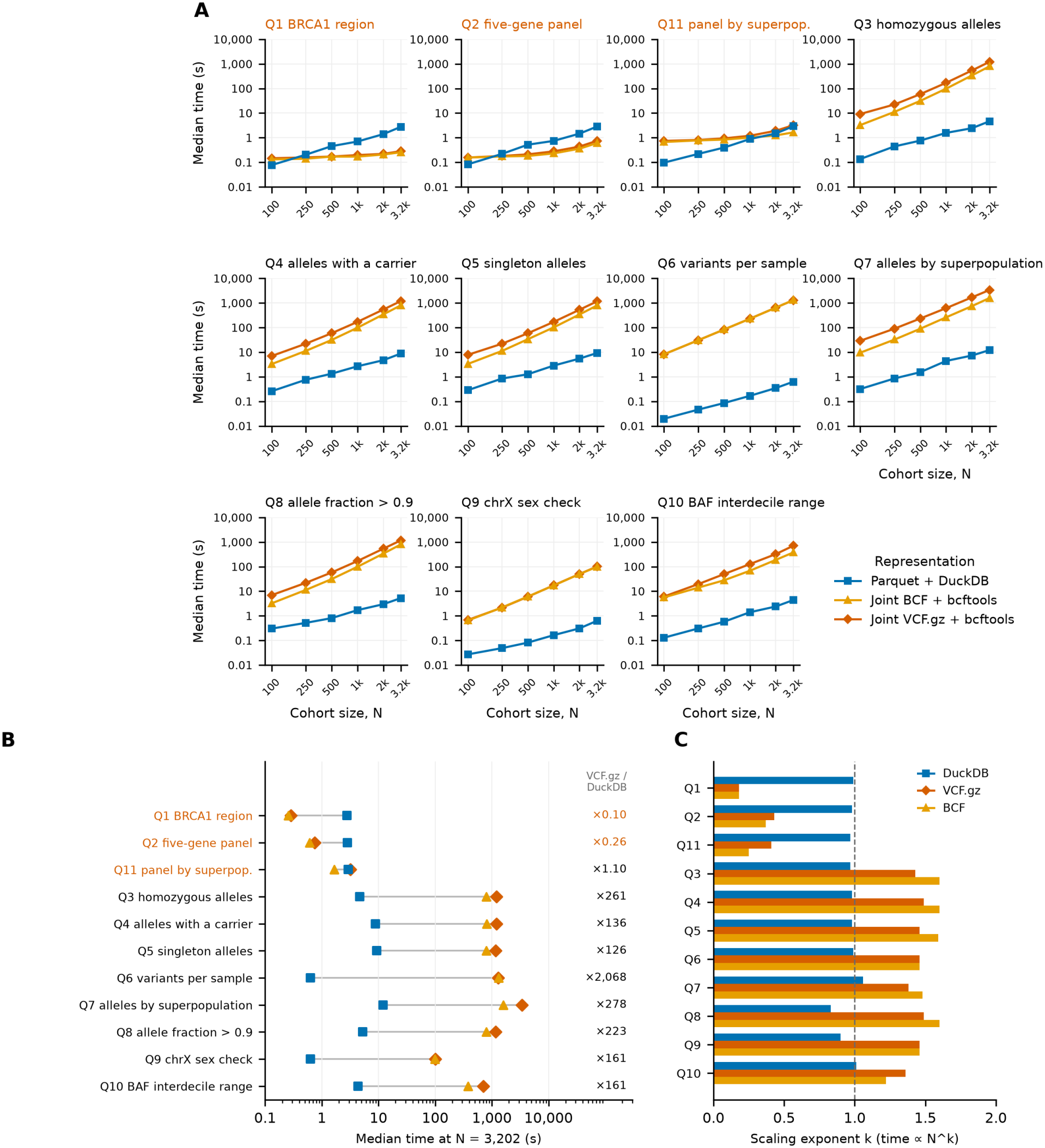
Query time. (A) Median query time by cohort size for all eleven queries, grouped by access pattern (page cache cleared before each repetition; both axes logarithmic, same scale in every panel); titles in orange mark the positional queries, in which the joint files were faster. (B) Median query time at the largest cohort for every query and tool; the numbers at the right are the ratio of VCF.gz to DuckDB time (in orange, below 1: bcftools faster). (C) Exponent k of the fit time = a·N^k over the cohort sizes; the dashed line marks time proportional to cohort size.

In the other eight queries DuckDB was faster at every size, and the gap grew with N (Figure 2A,B). At 3,202 samples, DuckDB was 126 to 2,068 times faster than bcftools on VCF.gz and 86 to 2,085 times faster than bcftools on BCF (Figure 2B). DuckDB took 4.7 to 9.2 s in the three cohort scans, against 19 to 20 min with VCF.gz and 13 min with BCF, and 0.6 to 5.3 s in the three quality-control queries, against 2 to 20 min and 2 to 13 min. The largest ratio was in Q6, which counts variants per sample: 0.63 s with DuckDB against 1,297 s (22 min) with VCF.gz and 1,308 s with BCF. The longest time was in Q7, which joins genotypes with population labels: 12.13 s with DuckDB against 3,370 s (56 min) with VCF.gz and 1,589 s with BCF. In Q3, the ratio to VCF.gz rose from 68 at 100 samples to 261 at 3,202 without any change in the query.

The difference was in slope, not in constant (Figure 2C). DuckDB time grew in proportion to cohort size in all eleven queries (k from 0.83 to 1.06; median 0.98). In the eight non-positional queries, bcftools time grew faster, with k from 1.36 to 1.49 (median 1.46) on VCF.gz and from 1.22 to 1.60 (median 1.54) on BCF (all fits with R² of at least 0.99). BCF was up to 2.12 times faster than VCF.gz in these queries, but had a similar or larger exponent in all but Q10.

Running the eleven queries once at 3,202 samples took 54 s with DuckDB, 2.8 h with VCF.gz, and 1.8 h with BCF.

The coefficient of variation of DuckDB had a median of 5.60% (maximum 78.08%); it exceeded 20% in 16 of the 66 cells, all with median times of 13 s or less, consistent with the variation of cold Parquet reads. The relative range of bcftools had a median of 1.75% in the cells of 1 s or more, with one outlier of 97% (Q3 at 100 samples on VCF.gz).

With a warm page cache at 3,202 samples, bcftools took 0.94 to 1.03 times its cold time (median 0.99), so its cost was decoding the joint file, not reading the disk (all values in Figure S1). DuckDB was up to 6.45 times faster (median 1.59), most in the positional queries: Q1 and Q2 took 0.43 and 0.73 s, against 0.29 and 0.74 s with bcftools on VCF.gz, and Q11 took 0.83 s, against 3.06 s; Q7, limited by the population join rather than by reading, was unchanged (0.98 times its cold time). The eight cohort scans remained 112 to 3,807 times faster with DuckDB.

Normalizing the joint files once beforehand removed part of the bcftools time but not the gap. At 3,202 samples, the five cohort scans that normalized inside the command (Q3, Q4, Q5, Q7, and Q8) took 3.5 to 20.1 min on the normalized BCF, 1.3 to 3.8 times less than with normalization in the command, and 9.8 to 51.2 min on the normalized VCF.gz (1.1 to 2.1 times less); DuckDB remained 24 to 99 times faster than the normalized BCF. The positional queries Q1, Q2, and Q11 took at most 2.9 s either way, and all answers were unchanged. The pattern at 1,000 samples was the same.

Peak memory of bcftools in Q10 at 3,202 samples was 5.99 GB on VCF.gz and 3.48 GB on BCF, set by a few highly multiallelic sites: the largest had 305 alternative alleles, and only 10 of the 1,963,481 sites had more than 100.

### 3.3. Concordance of Answers

At 3,202 samples, the joint files held 2,032,638 distinct alleles with at least one carrier (Q4). Concordance exceeded 99.99% in every comparison, and every difference had an identified cause. The two joint formats gave identical answers in all 66 comparisons, and DuckDB and the joint files gave identical answers in 47 of 66 comparisons, including Q1, Q2, Q3, Q6, Q9, Q10, and Q11 at every cohort size (Figure 3A). Q9 identified 1,601 samples as having one X chromosome, against 1,599 registered as male. Q4 and Q7 differed by one allele at every size, and Q8 at 3,202 samples, always the same insertion, which bcftools norm -f aligns to the left and the SQL trimming does not (chr22:42128936). Q5 differed by 8 to 20 alleles, at most 0.005% of the answer, always with fewer singletons in DuckDB. The cause was on the Parquet side: when one sample carried the allele in two records of its file, the SQL query, which counts rows (chosen for speed), found two rows and did not count a singleton. At 3,202 samples this happened in 12 alleles, all in *HBA1*, *HBA2*, *GBA1*, and *CYP2D6*, genes with a paralog or pseudogene of similar sequence; counting distinct samples instead of rows gave 923,592 singletons, the bcftools answer.

**Figure 3.**
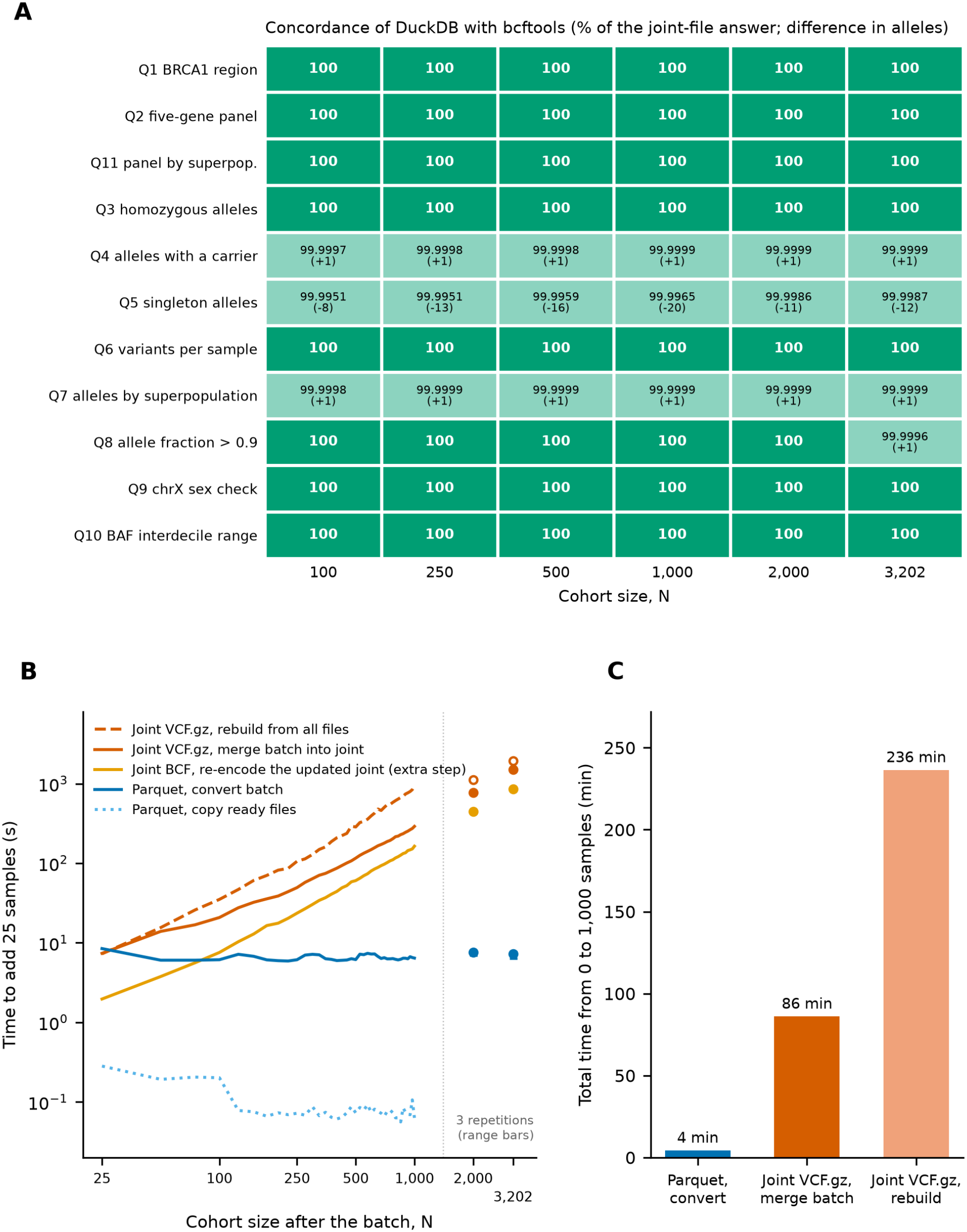
Concordance of answers and incremental ingestion. (A) Concordance of the answers of DuckDB on Parquet with those of bcftools on the joint files, as a percentage of the joint-file answer (truncated to four decimals), with the difference in alleles (DuckDB minus joint file) in parentheses; dark cells are identical answers. Joint VCF.gz and joint BCF gave identical answers in all comparisons; Section 3.3 explains the differences in Q4, Q5, Q7, and Q8. (B) Time to add each batch of 25 samples, by cohort size after the batch, from zero to 1,000 samples (lines), and the same batch at 2,000 and 3,202 samples (points: median of three repetitions, bars from minimum to maximum; open circles: rebuild in two levels); both axes logarithmic. (C) Total time to build the 1,000-sample cohort with the three main strategies.

Compared item by item, the answers agreed as closely as the totals. At 3,202 samples, the allele sets of Q1, Q2, Q3, and Q11 were identical; those of Q4, Q7, and Q8 differed only by the insertion above, present only in DuckDB; and the 923,580 singletons of DuckDB were all among the 923,592 of bcftools. The per-sample answers were identical in all 3,202 samples: the number of non-reference genotypes of each sample (Q6; 168,647,018 in total), its chrX heterozygous/homozygous ratio (Q9), and its interdecile range (Q10; largest difference 9 × 10⁻⁷). The comparison at 1,000 samples gave the same pattern.

### 3.4. Incremental Ingestion

The cohort was built from zero to 1,000 samples in 40 batches (Figure 3B). Converting a batch of 25 samples to Parquet took 6.5 ± 0.5 s (mean ± SD of 40 batches) at every cohort size, with no trend (k = −0.01; R² = 0.03), and copying ready Parquet files took a median of 0.07 s (maximum 0.28 s). Merging the batch into the joint VCF.gz grew with cohort size, from 7.4 s for the first batch to 290.4 s for the last (k = 1.05; R² = 0.99), and rebuilding the joint file grew from 7.3 s to 950.2 s (k = 1.35; R² = 0.99). Re-encoding the joint file as BCF added 2.0 s to 163.6 s per batch.

The joint files were faster only for the first batch. Parquet conversion was already cheaper than both rebuilding and merging in the batch that reached 50 samples, and the gap widened with every batch: in the batch that reached 1,000 samples, merging took 45 times and rebuilding 148 times longer than conversion (Figure 3B). Building the cohort from zero to 1,000 samples took 4.3 min with Parquet conversion, 86.1 min (19.8 times longer) by merging batches into the joint VCF.gz, and 236.4 min (54.4 times longer) by rebuilding it (Figure 3C). The pattern held in larger cohorts (Figure 3B). Converting the same batch of 25 samples took 7.6 s at 2,000 samples and 7.3 s at 3,202, whereas merging it into the joint VCF.gz took 769 s and 1,514 s (101 and 207 times longer), and rebuilding the joint file in two levels took 1,118 s and 1,928 s (147 and 264 times longer). Re-encoding as BCF added 445 s and 858 s. The three repetitions differed by at most 6% for the joint strategies and 18% for conversion.

### 3.5. Disk Size

Sizes grew in proportion to cohort size in all representations (Figure 1B). At 3,202 samples, the Parquet files occupied 7.87 GB, the per-sample VCF.gz files 10.44 GB, the joint BCF 6.83 GB, and the joint VCF.gz 6.48 GB (Figure 1C). Parquet was therefore 1.33 times smaller than the per-sample VCF.gz files, but 1.15 times larger than the joint BCF and 1.22 times larger than the joint VCF.gz.

### 3.6. Local Quality-Control Limits

The four quality-control metrics of the 3,202 samples took 8.7 s to compute in one DuckDB query with a cold page cache (Figure 4). Two of them depended on ancestry. Between the 2.5th and 97.5th percentiles, variants per sample ranged from 58,336 to 61,381 in AFR samples and from 47,592 to 53,779 in the other four superpopulations, and the autosomal heterozygous/homozygous ratio from 1.85 to 2.13 in AFR and from 1.14 to 1.96 in the others. Pooled limits would therefore have flagged 80 AFR and 50 AMR samples for the number of variants, and 75 AFR and 58 AMR samples for the heterozygous/homozygous ratio. The transition/transversion ratio (pooled limits 2.52 to 2.59) and the allele-fraction spread (0.205 to 0.243) had similar limits in every superpopulation, so pooled limits served for them.

**Figure 4.**
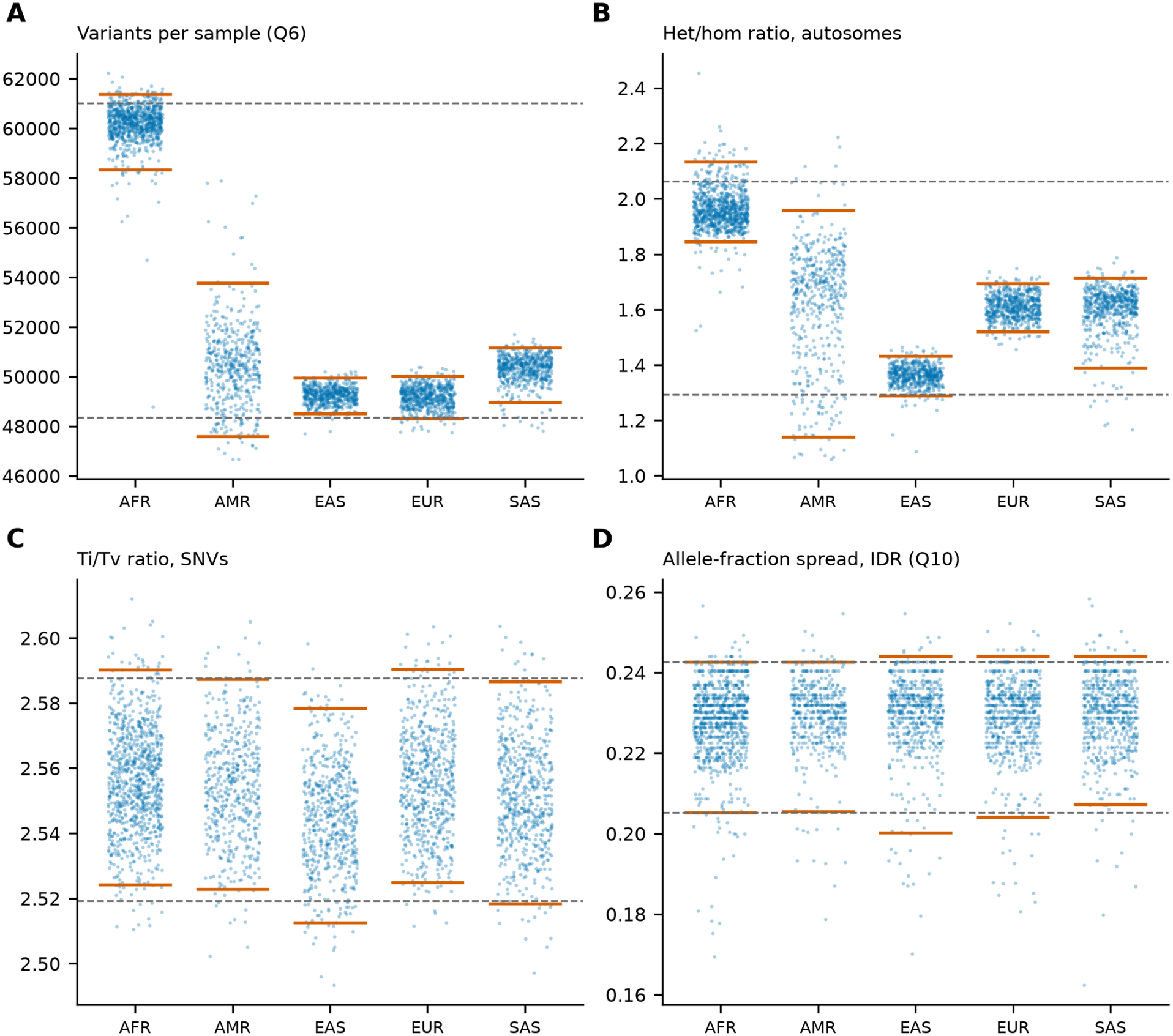
Local quality-control limits per sample in the 3,202-sample cohort, by superpopulation. (A) Variants per sample (Q6). (B) Autosomal heterozygous/homozygous ratio. (C) Transition/transversion ratio of single-nucleotide variants. (D) Interdecile range of the heterozygous allele fraction (Q10). Points are samples; solid lines are the nonparametric 2.5th and 97.5th percentiles of each superpopulation, and dashed lines those of the pooled cohort (CLSI EP28).

### 3.7. Clinical Questions on the Cohort

Once the allele table of the cohort existed (76 s to build), joining it to ClinVar took 0.7 s (Figure S2E). The cohort carried 2,508 pathogenic or likely pathogenic alleles with at least two review stars; 2,301 (91.7%) were seen in a single superpopulation, and 969 (38.6%) had no global frequency in ClinVar (Figure S2A,B). Eleven had an FAF95 above 1% in one superpopulation, at 1.6 to 22.9 times the ExAC frequency in the eight with one. They included well-known population-specific alleles, such as HBB p.Glu7Val (HbS; 10.0% in AFR), GJB2 p.Val37Ile (7.3% in EAS), and TTR p.Val142Ile (2.0% in AFR) (Supplementary Results): the screen recovered known alleles in the expected groups, and none was a candidate for reclassification on frequency alone (Figure S2C). Among the variants of uncertain significance, 433 had an FAF95 above 1% in some superpopulation, and 333 of them reached their threshold (1% for 304, 5% for 29) only by group and not in the pooled cohort (Figure S2D).

## 4. Discussion

In this benchmark of a laboratory-scale exome cohort on one mini PC, per-sample Parquet files queried with DuckDB gave the same answers as bcftools on joint files, answered every cohort-wide query in 0.6 to 12 s at 3,202 samples, and accepted new batches at a constant cost. Joint VCF.gz and BCF files took from 99 s to 56 min for the same queries, with times growing faster than cohort size, but remained better for retrieving a known region and were smaller on disk.

Parquet did not save disk space, since with the same 48 fields it was larger than the joint VCF.gz; storage comparisons need the same content on both sides, and specialized compressors make VCF data smaller still [17,18]. The gain was in query time. A joint file spreads the genotypes of one sample across every row, so a question about each sample must decode the whole file, in bcftools as a single-threaded text extraction followed by other programs. As samples are added, each row becomes longer and the number of distinct variants grows, which is consistent with the superlinear exponents we observed. A per-sample columnar layout reads only the needed columns and adds one small file per sample, which gives a cost proportional to cohort size. The largest ratios came from what VCF expresses worst: counting per sample (Q6), joining with population labels (Q7), and computing a percentile (Q10). BCF cut times by up to 2.1-fold, so part of the cost is text parsing, but it did not change the slope.

The positional queries show the other side. With an index, bcftools reached a region in a fraction of a second, whereas DuckDB opened every sample file; with a warm page cache, as on a computer that keeps recent files in memory, DuckDB also answered them in under 1 s. Parquet partitioned by chromosome would probably narrow it further, but we did not test it. In practice, single-gene lookups are fast in both designs (under 4 s at 3,202 samples), whereas cohort-wide questions on joint files take minutes at 1,000 samples and up to an hour at 3,202.

Other formats that run on one computer address parts of the same problem. PLINK 2 stores genotypes in a compact binary format for association and population-genetic analyses [33], VCF Zarr stores the VCF fields as arrays that can be read by field or by sample [34], and TileDB-VCF and GenomicsDB keep variants in sparse arrays [16]. We did not compare them. We chose per-sample Parquet files because they keep all fields, take new samples without rewriting existing files, and are queried in standard SQL by general-purpose tools that information technology teams already use. One table partitioned by chromosome, or one long table rewritten at intervals, are other Parquet layouts that we did not test.

Checking that both sides returned the same answer was a precondition for comparing times, as a method comparison is for adopting a new assay. The joint VCF.gz and BCF always agreed, which places the residual differences in the change from per-sample to joint files. With alleles in their minimal representation on both sides [35], the differences came down to a handful of alleles in millions. Tracing the Q5 differences allele by allele placed their cause in duplicated records of genes with paralogs, so benchmarks of storage formats should compare answers allele by allele, not only totals.

Ingestion followed the same pattern as query time. Adding samples to a set of per-sample files costs the same regardless of how many files exist, whereas adding to a joint file rewrites it, so the cost grows with the cohort, and rebuilding grew faster than linearly. With conversion spread over 16 processes, merging into a joint file was faster only for the first batch of 25 samples, so even a small laboratory would recover the conversion cost at once; at 3,202 samples, adding 25 samples to the joint file took 25 min, against 7 s with Parquet. If the sequencing pipeline wrote Parquet directly, adding a batch would take less than a second.

For a clinical laboratory, the practical consequence is that cohort questions become part of routine work instead of separate projects. With answers in seconds and a constant cost per batch, the cohort can be updated after every sequencing run, and the distribution of sample quality metrics, such as variants per sample (Q6) or the spread of allele fractions (Q10), can be recomputed each time as local limits for the next sample, in the way reference intervals are derived from a laboratory’s own population [8]. As with reference intervals, some metrics need partitions: here, the number of variants and the heterozygous/homozygous ratio differed by ancestry, and pooled limits would have flagged dozens of samples. The same files support other laboratory checks, such as listing calls that recur for technical reasons (here, indels were 172 times more frequent, relative to SNVs, in homopolymers of ten or more bases than outside them; Supplementary Results) or the variants that fall under the primers and probes of a new targeted test. They also give the laboratory the frequency of a variant in the population it serves, an input of variant classification [5] that public databases cannot supply: here, nine in ten pathogenic alleles were confined to one superpopulation, four in ten had no global frequency in ClinVar, and a screen by group returned established alleles such as HbS and TTR p.Val142Ile (Figure S2). The local frequency is thus informative, but, as these alleles show, it cannot reclassify a variant by itself.

Before clinical use, the files and queries would need validation like any other part of the bioinformatics pipeline, under ISO 15189 and the AMP/CAP recommendations for bioinformatics pipelines [36,37]. The comparison made here can serve as a model: a laboratory can run its own queries on both representations of its cohort, accept the Parquet answers when they agree allele by allele, and repeat the check whenever the pipeline, the reference genome, or the software version changes. Backup, version control, and the removal of a patient’s data when consent is withdrawn are simpler with one file per sample, because each operation touches one file and the cohort tables are recomputed in seconds. The files hold identifiable genetic data, and DuckDB has no user accounts or access control of its own, so their protection depends on the computer: encrypted disk, access limited to the genomics team, and an access log, as data-protection laws such as the Brazilian LGPD require [38].

This study has limitations. All measurements came from one mini PC running Linux under WSL2; other hardware or native Linux may give different results. bcftools gained little from threads because normalization runs on one core; normalizing the joint file once beforehand shortened the cohort scans without changing the conclusions, and splitting the work by chromosome could shorten the VCF side further and was not tested. Six cohort sizes give no confidence interval for the exponents, so small differences between VCF.gz and BCF should not be over-read. In Q5, the SQL query counted rows instead of distinct samples and missed 8 to 20 singletons at each cohort size; it was kept as measured. Finally, we measured exome regions only; whole genomes are about two orders of magnitude larger.

Despite these limitations, the design is easy to adopt. It needs no dedicated server, cluster, or database administration, so the genomics section can keep its cohort current itself; the files remain open and readable by other tools, and the queries are written in standard SQL. Large cohort projects such as UK Biobank and TOPMed have used dedicated formats and computing platforms [39,40]; our results suggest that a clinical laboratory with a few thousand exomes can query its cohort on a desktop computer.

## 5. Conclusions

For a cohort of 3,202 exomes on one mini PC, per-sample Parquet files queried with DuckDB were slightly larger than a joint VCF.gz but answered cohort-wide questions in seconds instead of minutes to hours, with time proportional to cohort size. Joint files indexed by position remained faster for retrieving a known region. Adding samples to Parquet cost the same at every cohort size, whereas updating the joint file grew with the cohort. A laboratory can keep both: joint or per-sample VCF files for exchange and regional lookup, and Parquet files for cohort analysis and the quality control of each new run.

## Supplementary Material

### Supplementary Methods

#### Allele counts by group

Allele counts came from the per-sample Parquet files, with the genotype rules and the minimal representation of the benchmark. Each genotype contributed its number of copies of the allele (two for a homozygote), counted inside the record; when a sample carried the same allele in two records, the larger count was kept. Three kinds of record were left out: those written by the dedicated callers of DRAGEN (CYP2D6, GBA, CYP21A2, and HBA; field TargetedCaller), which repeat positions that the standard caller already covers; the spanning-deletion placeholder (*), which is not an allele; and chrX, chrY, and chrM, where a sample does not have two chromosomes. Before these exclusions, the script counted 2,032,639 distinct alleles, the DuckDB answer to Q4; after them, 1,970,882 autosomal alleles remained. The allele number of a superpopulation was twice its number of samples. The scripts checked that the reference allele of 20,000 alleles matched the reference genome and that no allele count exceeded the allele number of its group.

#### Frequency

FAF95 was the lower bound of the one-sided 95% Clopper-Pearson interval of the allele frequency [31], obtained from the regularized incomplete beta function and tested against the two cases with a closed form. The expected number of homozygotes in a superpopulation was the squared allele frequency times its number of samples (Hardy-Weinberg).

#### ClinVar

The GRCh38 VCF was downloaded from the NCBI FTP site and converted to Parquet in the minimal representation of the benchmark. Review stars followed the ClinVar scheme (practice guideline, 4; expert panel, 3; multiple submitters without conflicts, 2; single submitter or conflicting, 1; otherwise 0). Pathogenic or likely pathogenic alleles were those classified as Pathogenic, Likely pathogenic, or Pathogenic/Likely pathogenic with at least two stars; classifications qualified as low penetrance, risk allele, drug response, or association were left out, because such alleles are expected at high frequency. Variants of uncertain significance needed at least one star. The global frequency was the ExAC value in the ClinVar file [32]; the 1000 Genomes value in the same file was not used, because it is not independent of this cohort. The names in Figure S2C are the ClinVar titles retrieved by genomic coordinate.

#### Reference context

For each allele, the reference sequence after the anchor base gave the length of the homopolymer (run of one base) and of the short tandem repeat (unit of two to six bases, three or more copies).

### Supplementary Results

#### Variant spectrum by superpopulation

SNVs were 90.0% to 90.5% of the distinct alleles of each superpopulation, the transition/transversion ratio was 2.54 to 2.58, and deletions outnumbered insertions 1.08 to 1.14 times. Of the indels, 38.5% changed one base and 62.5% three bases or fewer; the longest were a deletion of 99 bases and an insertion of 144. The share of alleles carried by a single sample depended on the size and on the history of the group: with every superpopulation reduced to 490 samples, it ranged from 31.1% (AMR) to 48.1% (EAS).

#### Frequency criterion

Of the 1,970,882 autosomal alleles, 182,436 exceeded 1% in the pooled cohort, 305,533 in the superpopulation of highest frequency, and 257,818 when that frequency was replaced by its FAF95.

#### Indels in repeats

Relative to SNVs, indels were 172 times more frequent where the reference had a homopolymer of ten or more bases than where it had none (9.88 against 0.057 indels per SNV). In those homopolymers, 46.4% of the deletions exceeded 1% in some superpopulation, against 15.9% outside them, and the median depth of the carriers fell from 34 to 28. The deletion/insertion ratio was 1.84 outside repeats and 0.62 in homopolymers of six or more bases. These are signs of systematic miscalls, and 2,863 of the 188,329 capture intervals were listed as unreliable for indels (indel_unreliable_intervals.csv in the repository).

#### Clinical questions

The eleven pathogenic or likely pathogenic alleles with FAF95 above 1% in one superpopulation were HBB p.Glu7Val (HbS; 10.0% in AFR), GJB2 p.Val37Ile (7.3% in EAS), the CFTR 5T allele (c.1210-12T[5]; 5.3% in AFR), CYP21A2 p.Val282Leu (4.8% in AMR), GJB2 p.Met34Thr (2.1% in EUR), TTR p.Val142Ile (2.0% in AFR), BCHE p.Asp98Gly (1.9% in EUR), ABCA4 p.Arg2107His (1.7% in AFR), CD36 p.Thr111fs (1.6% in EAS), C6 p.Asp627fs (1.6% in AFR), and HBB p.Glu7Lys (HbC; 1.5% in AFR) (pathogenic_alleles_above_1pct.csv in the repository). Several are well-known alleles that are common in specific populations: HbS and HbC, which protect against malaria [41]; the two GJB2 alleles, which cause mild to moderate hearing loss with incomplete penetrance [42]; and TTR p.Val142Ile (Ile 122 in the older numbering), carried by 3.9% of Black Americans in an earlier series [43]. The count of homozygotes told them apart: HbS had 1 homozygote against 9.0 expected, as expected for an allele whose homozygotes have sickle cell disease in a panel of adults recruited as healthy, whereas GJB2 p.Val37Ile had 5 against 3.1 and the CFTR 5T allele 6 against 2.5. CYP21A2 is one of the four loci for which DRAGEN has a dedicated caller, because of its homologous pseudogene; the standard calls used here are less reliable there, so its frequency should be read with caution. Of the 3,202 samples, 2,559 (79.9%) carried at least one of the 2,508 alleles, from 67.2% (SAS) to 89.3% (EUR); these are figures of a reference panel, not of a clinical cohort. Of the 99,757 autosomal pathogenic or likely pathogenic alleles with at least two stars in ClinVar, 99,202 (99.4%) lay inside the capture target. The variants of uncertain significance above 1% are listed in vus_above_1pct.csv in the repository.

**Figure S1.**
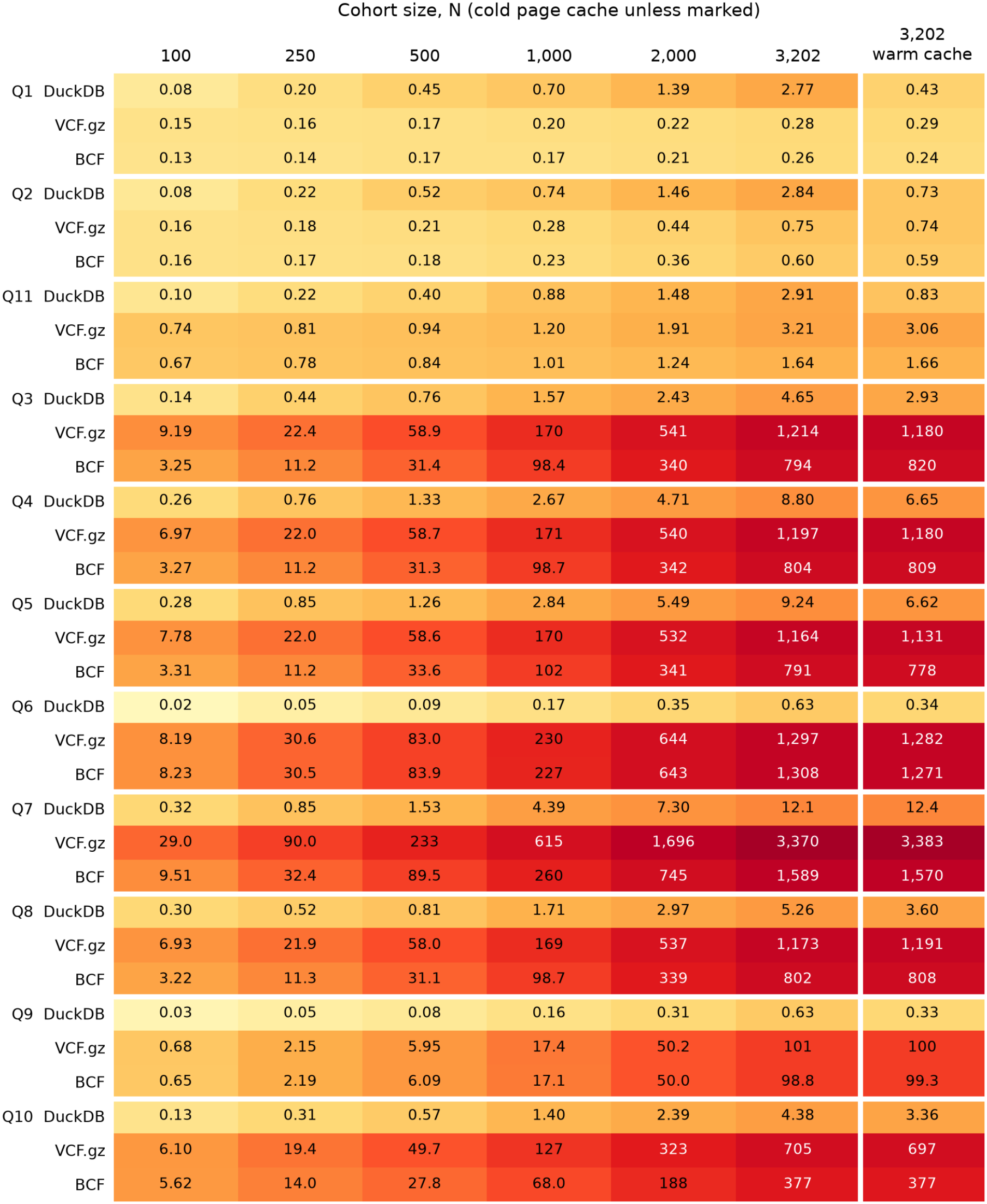
Median query time (s) for every query, tool, and cohort size (supplementary), with the page cache cleared before each repetition (three repetitions), and at 3,202 samples with a warm page cache (DuckDB three repetitions, bcftools one). The color scale is logarithmic.

**Figure S2.**
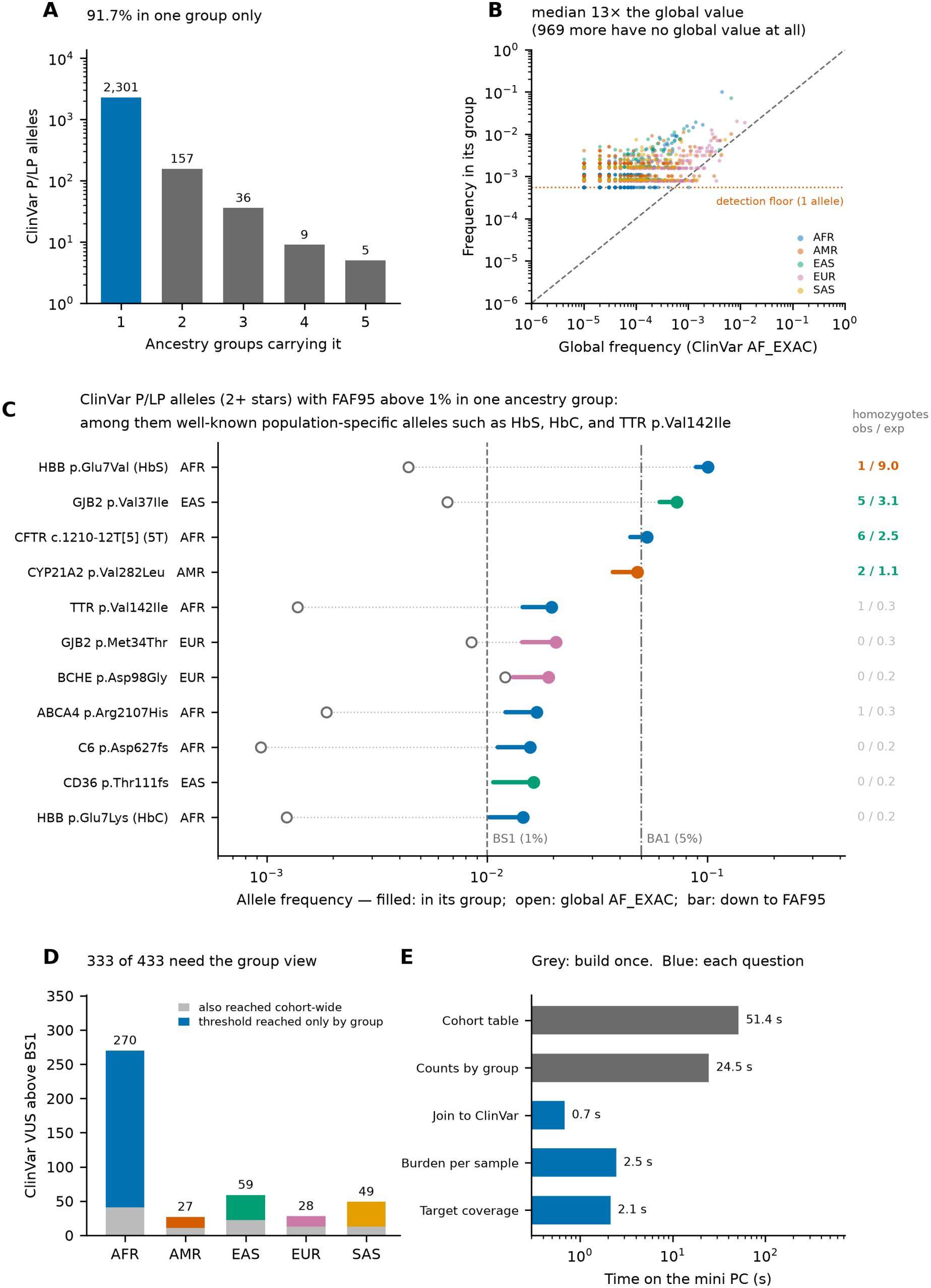
Clinical questions answered on the cohort joined to ClinVar (supplementary; 3,202 samples, autosomes). (A) Number of superpopulations in which each of the 2,508 pathogenic or likely pathogenic alleles (two or more review stars) was seen. (B) Frequency of each allele in the superpopulation that carries it most, against its global frequency in ClinVar (ExAC); the dotted line is the lowest frequency the cohort can observe (one allele), and the median ratio in the title is over the 94 alleles seen at least five times. (C) The eleven alleles with FAF95 above 1% in one superpopulation: frequency in that group (filled), FAF95 (end of the bar), and global frequency (open); at the right, homozygotes observed and expected under Hardy-Weinberg in the group, in green when in excess and in orange when depleted. (D) Variants of uncertain significance with FAF95 above 1% in some superpopulation; in color, those whose threshold was reached only by group. (E) Time of each step on the mini PC; the grey steps are done once per update of the cohort.

## Data Availability

The 1000 Genomes Project data reanalyzed with DRAGEN v4.4 are openly available in the AWS Open Data registry (bucket 1000genomes-dragen-v4-4-7). ClinVar (GRCh38 VCF, file date 29 November 2026) was obtained from the NCBI FTP site. The result files, the scripts that produced the figures and values, and the text of all queries are available at https://github.com/gbbarra/genomic-lakehouse-1kg-benchmark, archived in Zenodo (https://doi.org/10.5281/zenodo.24910586).

## CRediT authorship contribution statement

**Pedro G. Mesquita:** Conceptualization, Methodology, Software, Formal analysis, Investigation, Writing – original draft, Writing – review & editing, Visualization, Project administration; **Anderson C. dos Santos:** Methodology, Software, Formal analysis, Writing – review & editing; **Amanda M. R. Lamas:** Methodology, Validation, Investigation, Visualization, Writing – review & editing; **Daniel C. Cardoso:** Conceptualization, Methodology, Validation, Investigation, Writing – review & editing; **Rafael H. Jácomo:** Conceptualization, Resources, Supervision, Funding acquisition, Writing – review & editing; **Lídia F. A. Nery:** Conceptualization, Resources, Supervision, Funding acquisition, Writing – review & editing; **Gustavo B. Barra:** Conceptualization, Writing – review & editing, Supervision, Project administration. All authors critically revised the manuscript, approved the final version, and agree to be accountable for all aspects of the work.

## Ethics statement

Not applicable. The study used only anonymized, openly available data from the 1000 Genomes Project, and no informed consent was required.

## Data availability

The 1000 Genomes Project data reanalyzed with DRAGEN v4.4 are openly available in the AWS Open Data registry (bucket 1000genomes-dragen-v4-4-7). ClinVar (GRCh38 VCF, file date 29 November 2026) was obtained from the NCBI FTP site. The result files, the scripts that produced the figures and values (figuras_artigo.py), and the text of all queries are available at https://github.com/gbbarra/genomic-lakehouse-1kg-benchmark, archived in Zenodo (https://doi.org/10.5281/zenodo.24910586). The repository also holds the files cited in the text: queries.md, with the SQL statement and the bcftools command of each of the eleven queries, as they ran, and the awk and Python programs they call (run as printed on the 100-sample cohort, the 22 statements and commands returned the answers recorded in the campaign); pathogenic_alleles_above_1pct.csv, with the eleven alleles of Figure S2C, their ClinVar titles, frequencies, and homozygote counts; vus_above_1pct.csv, with the 433 variants of uncertain significance with FAF95 above 1% in some superpopulation; indel_unreliable_intervals.csv, with the 2,863 capture intervals listed as unreliable for indels; and thread_sweep.csv, with the thread sweep made before the measurements.

## Declaration of generative AI and AI-assisted technologies in the manuscript preparation process

During the preparation of this work the authors used Claude (Anthropic), through Claude Code, to write and test the benchmark scripts, to write the scripts that generate the figures, and to revise the manuscript text. After using these tools, the authors reviewed and edited the content as needed and take full responsibility for the content of the publication.

## Acknowledgments

The authors thank Nara D. S. Pessoa, Ilária C. Sgardioli, Milena B. Torres, Rosenelle A. Benício, and Lorena M. Gama (Genomics Section, Sabin Diagnóstico e Saúde), and Janete Vaz and Sandra Costa, founders of Sabin Diagnóstico e Saúde.

## References

1. K. Manickam, M.R. McClain, L.A. Demmer, S. Biswas, H.M. Kearney, J. Malinowski, L.J. Massingham, D. Miller, T.W. Yu, F.M. Hisama, Exome and genome sequencing for pediatric patients with congenital anomalies or intellectual disability: an evidence-based clinical guideline of the American College of Medical Genetics and Genomics (ACMG), Genet. Med. 23 (2021) 2029–2037. 10.1038/s41436-021-01242-6.

2. C.R.D.C. Quaio, C.M. Moreira, G.M. Novo-Filho, P.R. Sacramento-Bobotis, M. Groenner Penna, S.F. Perazzio, A.P. Dutra, R.A. da Silva, M.N.P. Santos, V.Y.N. de Arruda, et al., Diagnostic power and clinical impact of exome sequencing in a cohort of 500 patients with rare diseases, Am. J. Med. Genet. C Semin. Med. Genet. 184 (2020) 955–964. 10.1002/ajmg.c.31860.

3. Y. Yang, D.M. Muzny, F. Xia, Z. Niu, R. Person, Y. Ding, P. Ward, A. Braxton, M. Wang, C. Buhay, et al., Molecular findings among patients referred for clinical whole-exome sequencing, JAMA 312 (2014) 1870–1879. 10.1001/jama.2014.14601.

4. K. Retterer, J. Juusola, M.T. Cho, P. Vitazka, F. Millan, F. Gibellini, A. Vertino-Bell, N. Smaoui, J. Neidich, K.G. Monaghan, et al., Clinical application of whole-exome sequencing across clinical indications, Genet. Med. 18 (2016) 696–704. 10.1038/gim.2015.148.

5. S. Richards, N. Aziz, S. Bale, D. Bick, S. Das, J. Gastier-Foster, W.W. Grody, M. Hegde, E. Lyon, E. Spector, et al., Standards and guidelines for the interpretation of sequence variants: a joint consensus recommendation of the American College of Medical Genetics and Genomics and the Association for Molecular Pathology, Genet. Med. 17 (2015) 405–424. 10.1038/gim.2015.30.

6. K.J. Karczewski, L.C. Francioli, G. Tiao, B.B. Cummings, J. Alföldi, Q. Wang, R.L. Collins, K.M. Laricchia, A. Ganna, D.P. Birnbaum, et al., The mutational constraint spectrum quantified from variation in 141,456 humans, Nature 581 (2020) 434–443. 10.1038/s41586-020-2308-7.

7. G. Jun, M. Flickinger, K.N. Hetrick, J.M. Romm, K.F. Doheny, G.R. Abecasis, M. Boehnke, H.M. Kang, Detecting and estimating contamination of human DNA samples in sequencing and array-based genotype data, Am. J. Hum. Genet. 91 (2012) 839–848. 10.1016/j.ajhg.2012.09.004.

8. Clinical and Laboratory Standards Institute, Defining, Establishing, and Verifying Reference Intervals in the Clinical Laboratory; Approved Guideline, Third Edition (CLSI document EP28-A3c), Clinical and Laboratory Standards Institute, Wayne, PA, 2008.

9. P. Danecek, A. Auton, G. Abecasis, C.A. Albers, E. Banks, M.A. DePristo, R.E. Handsaker, G. Lunter, G.T. Marth, S.T. Sherry, et al., The variant call format and VCFtools, Bioinformatics 27 (2011) 2156–2158. 10.1093/bioinformatics/btr330.

10. P. Danecek, J.K. Bonfield, J. Liddle, J. Marshall, V. Ohan, M.O. Pollard, A. Whitwham, T. Keane, S.A. McCarthy, R.M. Davies, et al., Twelve years of SAMtools and BCFtools, GigaScience 10 (2021) giab008. 10.1093/gigascience/giab008.

11. H. Li, Tabix: fast retrieval of sequence features from generic TAB-delimited files, Bioinformatics 27 (2011) 718–719. 10.1093/bioinformatics/btq671.

12. F.A. Nothaft, M. Massie, T. Danford, Z. Zhang, U. Laserson, C. Yeksigian, J. Kottalam, A. Ahuja, J. Hammerbacher, M. Linderman, et al., Rethinking Data-Intensive Science Using Scalable Analytics Systems, in: Proceedings of the 2015 ACM SIGMOD International Conference on Management of Data, ACM, 2015, pp. 631–646. 10.1145/2723372.2742787.

13. M.S. Wiewiórka, A. Leśniewska, A. Szmurło, K. Stępień, M. Borowiak, M. Okoniewski, T. Gambin, SeQuiLa: an elastic, fast and scalable SQL-oriented solution for processing and querying genomic intervals, Bioinformatics 35 (2019) 2156–2158. 10.1093/bioinformatics/bty940.

14. Hail Team, Hail: Scalable Genomic Data Analysis, 2020. https://github.com/hail-is/hail (accessed 5 December 2026).

15. M.S. Wiewiórka, D.P. Wysakowicz, M.J. Okoniewski, T. Gambin, Benchmarking distributed data warehouse solutions for storing genomic variant information, Database 2017 (2017) bax049. 10.1093/database/bax049.

16. S. Papadopoulos, K. Datta, S. Madden, T. Mattson, The TileDB Array Data Storage Manager, Proc. VLDB Endow. 10 (2016) 349–360. 10.14778/3025111.3025117.

17. S. Deorowicz, A. Danek, M. Kokot, VCFShark: how to squeeze a VCF file, Bioinformatics 37 (2021) 3358–3360. 10.1093/bioinformatics/btab211.

18. X. Luo, Y. Chen, L. Liu, L. Ding, Y. Li, S. Li, Y. Zhang, Z. Zhu, GSC: efficient lossless compression of VCF files with fast query, GigaScience 13 (2024) giae046. 10.1093/gigascience/giae046.

19. M.S. Hafidi, O. Kahramanoğulları, A. Dignös, J. Gamper, Relational Data Models for Genetic VCF data, Proc. VLDB Endow. 18 (2025) 4045–4053. 10.14778/3749646.3749674.

20. S. Kadri, A. Sboner, A. Sigaras, S. Roy, Containers in bioinformatics: applications, practical considerations, and best practices in molecular pathology, J. Mol. Diagn. 24 (2022) 442–454. 10.1016/j.jmoldx.2022.01.006.

21. Apache Software Foundation, Apache Parquet: Columnar Storage for the Hadoop Ecosystem, 2024. https://parquet.apache.org/ (accessed 5 December 2026).

22. S. Melnik, A. Gubarev, J.J. Long, G. Romer, S. Shivakumar, M. Tolton, T. Vassilakis, Dremel: interactive analysis of web-scale datasets, Proc. VLDB Endow. 3 (2010) 330–339. 10.14778/1920841.1920886.

23. D.J. Abadi, S.R. Madden, N. Hachem, Column-stores vs. row-stores: how different are they really?, in: Proceedings of the 2008 ACM SIGMOD International Conference on Management of Data, Association for Computing Machinery, 2008, pp. 967–980. 10.1145/1376616.1376712.

24. M. Raasveldt, H. Mühleisen, DuckDB: an Embeddable Analytical Database, in: Proceedings of the 2019 International Conference on Management of Data (SIGMOD’19), ACM, New York, NY, USA, 2019, pp. 1981–1984. 10.1145/3299869.3320212.

25. M. Armbrust, A. Ghodsi, R. Xin, M. Zaharia, Lakehouse: A New Generation of Open Platforms that Unify Data Warehousing and Advanced Analytics, in: 11th Conference on Innovative Data Systems Research (CIDR 2021), 2021. https://www.cidrdb.org/cidr2021/papers/cidr2021_paper17.pdf (accessed 5 December 2026).

26. K. Boufea, R. Finkers, M. van Kaauwen, M. Kramer, I.N. Athanasiadis, Managing Variant Calling Files the Big Data Way: Using HDFS and Apache Parquet, in: Proceedings of the Fourth IEEE/ACM International Conference on Big Data Computing, Applications and Technologies (BDCAT ’17), ACM, 2017, pp. 219–226. 10.1145/3148055.3148060.

27. K. Pavan, A. Saunders, AnnSQL: a Python SQL-based package for fast large-scale single-cell genomics analysis using minimal computational resources, Bioinform. Adv. 5 (2025) vbaf105. 10.1093/bioadv/vbaf105.

28. M. Byrska-Bishop, U.S. Evani, X. Zhao, A.O. Basile, H.J. Abel, A.A. Regier, A. Corvelo, W.E. Clarke, R. Musunuri, K. Nagulapalli, et al., High-coverage whole-genome sequencing of the expanded 1000 Genomes Project cohort including 602 trios, Cell 185 (2022) 3426–3440.e19. 10.1016/j.cell.2022.08.004.

29. Integrated DNA Technologies, xGen Exome Hyb Panel v2, 2023. https://www.idtdna.com/pages/products/next-generation-sequencing/workflow/xgen-ngs-hybridization-capture/pre-designed-hyb-cap-panels/exome-hyb-panel-v2 (accessed 5 December 2026).

30. M.J. Landrum, J.M. Lee, M. Benson, G.R. Brown, C. Chao, S. Chitipiralla, B. Gu, J. Hart, D. Hoffman, W. Jang, et al., ClinVar: improving access to variant interpretations and supporting evidence, Nucleic Acids Res. 46 (2018) D1062–D1067. 10.1093/nar/gkx1153.

31. N. Whiffin, E. Minikel, R. Walsh, A.H. O’Donnell-Luria, K. Karczewski, A.Y. Ing, P.J.R. Barton, B. Funke, S.A. Cook, D. MacArthur, et al., Using high-resolution variant frequencies to empower clinical genome interpretation, Genet. Med. 19 (2017) 1151–1158. 10.1038/gim.2017.26.

32. M. Lek, K.J. Karczewski, E.V. Minikel, K.E. Samocha, E. Banks, T. Fennell, A.H. O’Donnell-Luria, J.S. Ware, A.J. Hill, B.B. Cummings, et al., Analysis of protein-coding genetic variation in 60,706 humans, Nature 536 (2016) 285–291. 10.1038/nature19057.

33. C.C. Chang, C.C. Chow, L.C.A.M. Tellier, S. Vattikuti, S.M. Purcell, J.J. Lee, Second-generation PLINK: rising to the challenge of larger and richer datasets, GigaScience 4 (2015) 7. 10.1186/s13742-015-0047-8.

34. E. Czech, W. Tyler, T. White, B. Jeffery, T.R. Millar, B. Elsworth, J. Guez, J. Hancox, K.J. Karczewski, A. Miles, et al., Analysis-ready VCF at Biobank scale using Zarr, GigaScience 14 (2025) giaf049. 10.1093/gigascience/giaf049.

35. A. Tan, G.R. Abecasis, H.M. Kang, Unified representation of genetic variants, Bioinformatics 31 (2015) 2202–2204. 10.1093/bioinformatics/btv112.

36. International Organization for Standardization, ISO 15189:2022. Medical laboratories — Requirements for quality and competence, International Organization for Standardization, Geneva, 2022.

37. S. Roy, C. Coldren, A. Karunamurthy, N.S. Kip, E.W. Klee, S.E. Lincoln, A. Leon, M. Pullambhatla, R.L. Temple-Smolkin, K.V. Voelkerding, et al., Standards and guidelines for validating next-generation sequencing bioinformatics pipelines: a joint recommendation of the Association for Molecular Pathology and the College of American Pathologists, J. Mol. Diagn. 20 (2018) 4–27. 10.1016/j.jmoldx.2017.11.003.

38. Brasil, Lei n. 13.709, de 14 de agosto de 2018. Lei Geral de Proteção de Dados Pessoais (LGPD), Diário Oficial da União, Brasília, 2018.

39. C. Bycroft, C. Freeman, D. Petkova, G. Band, L.T. Elliott, K. Sharp, A. Motyer, D. Vukcevic, O. Delaneau, J. O’Connell, et al., The UK Biobank resource with deep phenotyping and genomic data, Nature 562 (2018) 203–209. 10.1038/s41586-018-0579-z.

40. D. Taliun, D.N. Harris, M.D. Kessler, J. Carlson, Z.A. Szpiech, R. Torres, S.A.G. Taliun, A. Corvelo, S.M. Gogarten, H.M. Kang, et al., Sequencing of 53,831 diverse genomes from the NHLBI TOPMed Program, Nature 590 (2021) 290–299. 10.1038/s41586-021-03205-y.

41. D.P. Kwiatkowski, How malaria has affected the human genome and what human genetics can teach us about malaria, Am. J. Hum. Genet. 77 (2005) 171–192. 10.1086/432519.

42. J. Shen, A.M. Oza, I. Del Castillo, H. Duzkale, T. Matsunaga, A. Pandya, H.P. Kang, R. Mar-Heyming, S. Guha, K. Moyer, et al., Consensus interpretation of the p.Met34Thr and p.Val37Ile variants in GJB2 by the ClinGen Hearing Loss Expert Panel, Genet. Med. 21 (2019) 2442–2452. 10.1038/s41436-019-0535-9.

43. D.R. Jacobson, R.D. Pastore, R. Yaghoubian, I. Kane, G. Gallo, F.S. Buck, J.N. Buxbaum, Variant-sequence transthyretin (isoleucine 122) in late-onset cardiac amyloidosis in black Americans, N. Engl. J. Med. 336 (1997) 466–473. 10.1056/NEJM199702133360703.

